# Habit-Constrained Dynamic Optimization of Plant-Based Dietary Strategies for Disability Prevention in Older Adults: A Deep Reinforcement Learning Study

**DOI:** 10.64898/2026.12.12.26370133

**Authors:** Zhijun He, Mingming Xu

## Abstract

**Background:** Diet intervention shows potential in preventing disability for older adults, but most existing evidence focus on static statistical associations and lacks dynamic intervention strategies for individuals. This study aims to develop a deep reinforcement learning (DRL) framework to recommend personalized and habit-constrained plant-based diets that may improve disability outcomes.

**Methods:** This study was based on longitudinal data (2008-2018) from the Chinese Longitudinal Healthy Longevity Survey (CLHLS) and included 1,933 adults aged 60 and above. Personalized plant-based diet index (PDI) was generated through the deep reinforcement learning (DRL) framework, which integrated a state model simulating individual state transitions and a policy model learning optimal habit-constrained strategies. The model performance was evaluated by comparing predicted disability under recommended PDI with observed outcomes, and by examining disability trajectory membership among participants whose observed PDI was concordant with model strategies.

**Results:** At baseline, the mean age was 75.1 years and participants with disability had a lower mean PDI (13.8) than those without disability (14.4). In the test samples, model-recommended PDI strategies were associated with a lower predicted disability burden and fewer high-disability states compared with observed disability levels. Moreover, the model-concordant subgroup was substantially enriched for the no-disability trajectory (62.9%) relative to the overall test sample (27.2%).

**Conclusion:** These findings suggest that disability prevention in older adults can be conceptualized as a longitudinal, habit-constrained dietary decision problem rather than static associations. The DRL framework may serve as a promising decision-support tool to guide adaptive nutrition strategies and promote healthy functional aging.

## 1. Introduction

Disability is a major determinant of health, independence, and quality of life in later life, and has become an increasingly important public health challenge in aging societies worldwide. In older adults, disability is closely linked to a range of adverse outcomes, including frailty, hospitalization, and mortality, while also imposing substantial burdens on families, healthcare systems, and long-term care arrangements [1,2]. Given its progressive and heterogeneous nature, preventing or delaying disability is a central goal of healthy aging.

Diet is a potentially modifiable determinant of functional aging. Previous studies have shown that dietary patterns are associated with disability and related outcomes in older adults, with plant-based dietary patterns attracting particular attention because of their links to cardiometabolic health, cognitive function, and successful aging [3–6]. However, the existing evidence remains limited in two important respects. First, plant-based diets are not uniformly beneficial, because diet quality matters: a healthier plant-based pattern may support function, whereas nutritionally unbalanced plant-based intake may fail to do so or even be harmful [6,7]. Second, most prior studies have examined dietary exposure and disability as static associations at the population level, often using cross-sectional or conventional longitudinal analyses [3,4,8,9]. Such approaches are useful for etiologic inference, but are less well suited to the practical question faced in geriatric care: how should dietary strategies be adjusted over time for a given individual as health status and functional capacity change?

This gap is especially important because aging is a dynamic process. Older adults differ markedly in baseline health, comorbidities, physiology, lifestyle, and habitual diet, and the same dietary recommendation may not have equivalent implications across individuals or across stages of functional decline [9–11]. In practice, dietary management for disability prevention is therefore not simply a matter of identifying one optimal diet for all older adults, but of identifying feasible and potentially beneficial adjustment pathways for specific individuals over time. This requires an analytical framework that can account for evolving health states, sequential decisions, and behavioral plausibility.

Recent advances in artificial intelligence (AI) have created new opportunities for such work. Machine learning approaches have been increasingly used in nutrition and medicine to predict health risks, stratify populations, and identify potential determinants of adverse outcomes [12–16]. However, most conventional machine learning models are fundamentally predictive rather than decision-oriented: they can estimate future risk based on historical data, but they do not naturally model how a sequence of actions may influence subsequent health states [14,15]. In contrast, reinforcement learning is designed for sequential decision-making, allowing an agent to learn strategies through interactions with dynamic environments [15,17]. Reinforcement learning and deep reinforcement learning have shown promise in several healthcare applications, including treatment optimization and adaptive disease management [18–21]. Yet their application to disability prevention in older adults remains limited, especially in relation to dietary strategy optimization.

At the same time, directly applying reinforcement learning to geriatric nutrition poses substantial challenges. Dietary behaviors are constrained by long-standing habits, acceptability, and real-world adherence, and unconstrained optimization may produce recommendations that are mathematically favorable but clinically implausible. Moreover, high-dimensional health states and long-term functional outcomes make the problem more complex than short-horizon treatment adjustment in acute care settings [22–24]. A more clinically relevant approach is therefore needed—one that retains the capacity of reinforcement learning to model sequential decisions, while constraining recommendations within a plausible behavioral range.

In this study, we developed a deep reinforcement learning framework to generate personalized, habit-constrained plant-based dietary strategies for older adults using longitudinal data from the Chinese Longitudinal Healthy Longevity Survey. Rather than treating diet as a static exposure, we formulated dietary management as a sequential decision problem in which plant-based dietary adjustments were linked to subsequent disability states over time. By integrating a state-transition model with a policy model and incorporating supervised constraints based on observed dietary behavior, we aimed to learn individualized dietary adjustment strategies associated with more favorable disability trajectories. Through this work, we sought to move beyond static dietary association analysis toward a decision-support framework for precision eating and healthy aging.

## 2. Methods

### 2.1 Data source and feature selection

This study was based on the Chinese Longitudinal Healthy Longevity Survey (CLHLS), which aimed to explore various factors affecting the quality of life and health for the older populations. The survey covered 23 provinces and cities across China, and conducted follow-up surveys on people aged 65 and above using stratified random sampling method [25,26]. To capture within-person dietary and functional status over time while maintaining an adequate analytic sample, we used four consecutive survey waves conducted in 2008, 2011, 2014, and 2018. Participants with available longitudinal data across these four waves were included in the present analysis. The CLHLS has been approved by the Research Ethics Committee of Peking University (reference: IRB00001052-13074), and all participants provided written informed consent.

The proportion of plant-based diet was the mainly focused intervention variable in this study, and we constructed the simplified Plant-Based Diet Index (PDI) using the Food Frequency Questionnaire (FFQ) in the CLHLS [7,27]. Specifically, participants were asked about their current frequency of consuming ten foods through the FFQ, namely fruits, vegetables, meat, fish, soy products, tea, garlic, eggs, sugar and pickles. According to the assignment rules of FFQ for dietary frequencies, the consumption frequency of meat, fish and eggs was categorized into four levels and scored: 0 = almost every day; 1 = at least once a week; 2 = at least once a month; 3 = rarely or never. For other plant-based foods, the frequency was scored in reverse order. The PDI was measured by summing the consumption frequency scores of the ten foods, ranging from 0 to 30, with higher PDI values indicating a greater proportion of plant-based diet.

Secondly, the health outcomes of individuals in this study were measured by disability, which was assessed using activities of daily living (ADL) and instrumental activities of daily living (IADL). ADL was evaluated by the Katz scale, including six basic activities: bath, dressing, toilet use, movement, incontinence, eating [28]. IADL was assessed by the Lawton scale, which includes eight evaluation indicators: telephony, shopping, meal preparation, housework, laundry, transportation, taking medication and financial management [29]. On this basis, we comprehensively evaluated the 14 activities of ADL and IADL. Activities were scored 1 if difficult or needing help, and 0 if completed independently. Finally, the disability level was calculated by summing the scores of all activities, ranging from 0 to 14, with higher values indicating more severe disability.

Additionally, to minimize the impact of confounding factors, this study included covariates to reflect the overall status of participants, which were divided into demographic features, health status and physiological indicators [9]. The demographic features included age, gender, education level, income and marital status. The health status were measured by mental health, social participation, sleep quality, number of chronic diseases and self-reported health. The specific evaluation methods for mental health and social participation are detailed in Supplementary Tables S1 & S2. Finally, indicators of hypertension, hypotension, heart rate, BMI, calf circumference and waist circumference were considered from the physiological dimension.

### 2.2 Deep reinforcement learning framework

#### 2.2.1 Preprocessing of the time-series data

In this study, individual information was integrated into time-series data composed of feature vectors. Specifically, the dataset includes four consecutive time points (2008, 2011, 2014, 2018), and variables at the same time point were integrated into a feature subset and fed into the deep reinforcement learning (DRL) model. Due to long survey intervals and human omission, the dataset contained missing information, which potentially affected decision-making of the model. Therefore, we used regression imputation to fill in the missing values for facilitating the model training. Meanwhile, medically meaningless or obvious outliers were removed during data preprocessing to ensure data accuracy and logical consistency. Finally, for the structured data needed for modeling, normalization was performed to eliminate the scale differences of continuous features, and one-hot encoding was used to transform discrete features into the model input format [30].

#### 2.2.2 Model principles and computational procedures

This study aimed to find the optimal PDI adjustment strategy for individuals to reduce or delay disability. The state changes and PDI decision-making process could be described using a markov decision process (MDP), which included several elements [17]: state set *S*, action *A*, transition probability *P*, reward function *R*, and discount factor γ. At each time step, the model observed the current state *s_t_* and selected the action *a_t_* based on the policy π(a|s). Then, the environment transitioned to the next state *s_t_*_+1_ according to the transition probability P(s′|*s_t_*, *a_t_*), and the reward r(*s_t_*, *a_t_*) were feedbacked to the model. The goal of MDP was to learn the policy model π(a|s) on the dataset to provide PDI optimization suggestions, thereby maximizing the cumulative reward 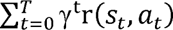, which represented the reduction or delay of disability.

To better simulate individual state changes and obtain effective PDI strategies, we used the DRL model to solve the MDP, which consisted of a state model and a policy model based on the structure of deep neural network. The state model learned state transitions and simulated the transition probability *P* from historical data, providing a basis for policy model learning and optimization. The policy model learned optimal actions based on states and iterateed with the state model. At each time step, the state model transitioned states and calculated rewards based on historical trajectories of individuals. The policy model generated PDI strategies according to the states and feeded them back to the state model, ultimately finding the optimal decision path through continuous iteration.

#### 2.2.3 Construction of state and policy model

We defined the state as a combination of disability and other covariates, with PDI serving as the action strategy in this study. The state model learned the patterns of individual state transitions, taking the current state *s_t_* and action *a_t_* as inputs to predict the next state *s_t_*_+1_. Specifically, *s_t_* comprised 17 variable dimensions, while *a_t_* represented the PDI decision action with a value range of 0-30. After each state transition, the reward r(*s_t_*, *a_t_*) was calculated based on the disability level of individual. Following the application methods of DRL models in other complex fields, we introduced a simple and intuitive reward function to prevent the model from converging to suboptimal solutions:

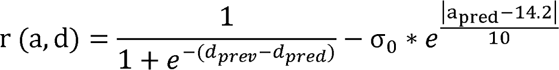

As the function shows, *d_prev_* and *d_pred_* represent the individual disability levels at the previous and subsequent time steps respectively. A higher reward value was assigned when the disability level decreased during state transitions. To prevent excessive adjustment of the PDI strategy, the constraint term was incorporated into the reward function, where a_pred_ denotes the adjusted PDI value and σ_0_=0.1. When the adjusted PDI deviated from the expectation of 14.2, a penalty was imposed to reduce the reward, thereby avoiding convergence to extreme values. Finally, the consistency loss 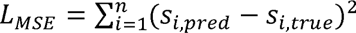 were used to train the state model, where *s_i_*_,*pred*_ and *s_i_*_,*true*_ represent the predicted and actual state of individual *i* respectively. The state model was optimized through backpropagation of *L_MSE_*, gradually approximating actual states and learning the patterns of state transitions.

Based on the state model, the policy model was constructed to provide reliable PDI adjustment strategies. Following the principles of MDP, the policy model took the current state *s_t_* as input and outputs the adopted PDI action *a_t_*. The joint loss combining reinforcement learning and supervised learning was used to train the policy model, which not only provided PDI strategies that maximized rewards but also incorporated constraints on individual dietary habits [23]. For the reinforcement learning component, the policy model updated strategies based on the predicted state trajectory from the state model, aiming to maximize cumulative reward values. Therefore, we set the policy gradient loss 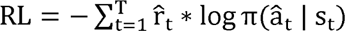, where 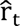 represented the reward value calculated based on the predicted disability level in the state model, and 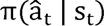 denoted the probability of adopting the predicted action 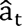 under state s_t_. For the supervised learning component, we assumed that the PDI strategy was constrained by individual dietary habits, which restricted the short-term adjustment range of PDI. Consequently, we set the supervised policy loss 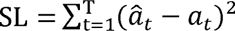, where 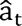 represents the predicted PDI from the policy model and *a_t_* denotes the actual PDI of the individual. A substantial difference between predicted and actual PDI at any time step would lead to a sharp increase in SL.

Furthermore, to enhance the exploratory capabilities of the policy model, we introduced the entropy regularization loss 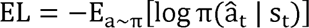, where E_a∼π_ denotes the expectation of the policy distribution. By increasing the entropy of the policy distribution, EL encouraged the model to adopt a more stochastic action selection strategy, thereby preventing premature convergence to a local optimum. Finally, the joint loss 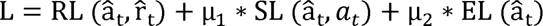 was used to train the policy model, where μ_1_ =0.2 and μ_2_ =0.01. Through backpropagation optimization of the joint loss L, the policy model could freely explore the optimal PDI strategies based on state trajectories while ensuring that the generated actions remained within the acceptable range of individuals.

#### 2.2.4 Model training and optimization

In this study, the dataset was randomly split into the training set (70%) and the testing set (30%). For the state model and policy model, we both adopted the three-layer neural network based on ResNet for training, with a hidden dimension of 512. Four residual blocks were introduced to mitigate gradient vanishing and explosion issues, enhancing the training depth and expressiveness of the network. On this basis, the model was optimized through backpropagation, trained over 1000 batches with a learning rate of 5e-4. The Adam optimizer was adopted for both state model and policy model, with a weight decay of 1e-5 to prevent overfitting.

In the training phase, we optimized the DRL model in two stages. Firstly, we trained the state model to simulate individual state trajectories, which was optimized by the consistency loss function. Secondly, the policy model estimated discrete action probabilities (0-30) based on individual states and selected the action with the highest probability as the PDI decision. The policy model was optimized by the joint loss function of RL, SL and EL, which enabled the model to maximize rewards while considering historical dietary habits, thereby enhancing the effectiveness and compliance of PDI adjustment strategies.

### 2.3 Performance evaluation of the DRL model

In model evaluation, we assessed the effectiveness of the DRL model in delaying or reducing disability using the test set data. Firstly, based on the baseline data in 2008, the trained DRL model was used to predict PDI adjustment strategies and disability levels for the test samples in 2011, 2014 and 2018. We then compared the predicted disability distribution under model-recommended dietary strategies with the observed disability distribution over the same period. This analysis was intended to assess whether the learned decision framework was associated with more favorable longitudinal disability patterns in retrospective data.

Secondly, the latent class growth analysis (LCGA) was applied to fit the disability trajectories of the test samples, thus revealing hidden subgroups and the potential association patterns [31]. On this basis, we identified individuals whose PDI were consistent with the recommendation by the DRL model, and observed their disability trajectories within the overall test samples. Consistent with previous studies, this method could indirectly assess the potential performance of DRL model in individual disability management [20]. If individuals who adopted the recommended PDI tended to follow trajectories with low disability risk, it indicates that the DRL model could correctly learn the patterns of individual state transition and provide appropriate intervention strategies.

### 2.4 Tailored prediction of dietary strategies and disability levels

Based on the DRL model in this study, we generated precise PDI intervention strategies for all samples over the next decade and predicted individual disability changes accordingly. Specifically, we used the overall sample data in 2018 as baseline input and employed the multi-step planning approach to forecast the PDI adjustment strategies of individuals. The planning horizon K was set to 4 steps, covering the years of 2018, 2021, 2024 and 2028. At each step, the policy model generated multiple candidate PDI actions, and the state model predicted the next state for each action.

Beam search algorithm was implemented to identify optimal pathways and prevent premature convergence to local optimum [32]. The algorithm evaluated all potential paths according to the reward function, and selected the top 4 paths with the highest rewards as candidates for the next step. After completing all forecasting steps, the path with the highest cumulative reward was identified as the final prediction output. Moreover, two constraints were incorporated to ensure the rationality and stability of prediction, where the smoothness constraints restricted PDI variations between consecutive periods, and diversity constraints introduced random noise to preventing over-reliance on single strategies in the policy model. On this basis, we visualized individual PDI intervention strategies and their dynamic changes, and predicted disability levels under adjusted PDI to assess the potential performance of the DRL-based system.

In summary, Figure 1 illustrates the analytical framework of this study, covering the entire process of sample selection and model construction. The algorithms and models in this study were constructed using the PyTorch framework in Python 3.7, with P<0.05 indicating statistical significance.

**Figure 1.**
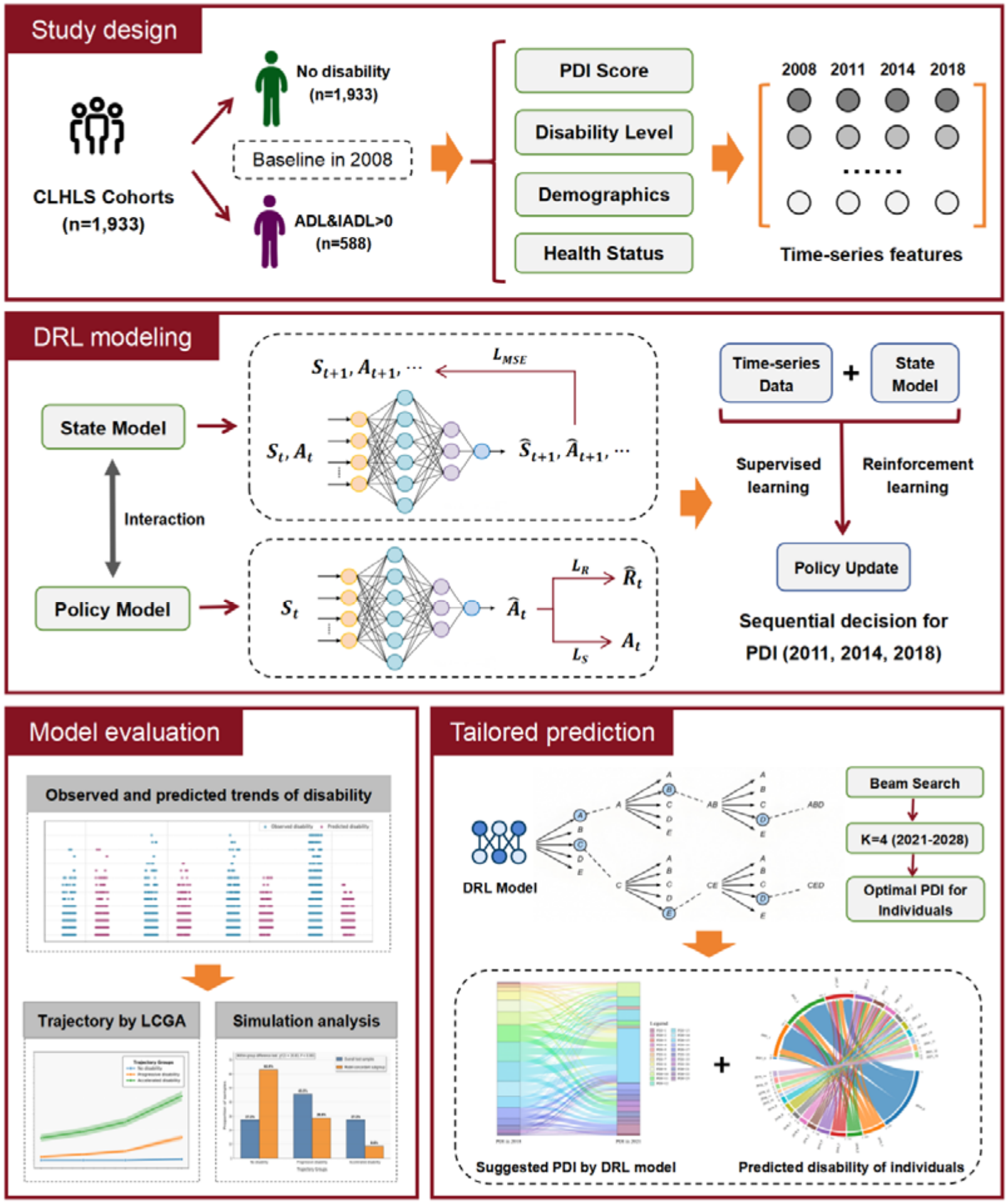
The analytical framework of this study

## 3. Results

### 3.1 Statistical characteristics of participants

A total of 1933 participants were included in this study for analysis, with 1345 individuals without disability and 588 individuals exhibiting varying degrees of disability. To transform participant information into a dynamic evolutionary process, we extracted multi-dimensional features from the sample data, which included the action feature (PDI) and the state vector composed of 18 variables. All features were discretized into four time steps (2008, 2011, 2014, 2018) to extract time-series information.

Table 1 shows the descriptive statistics of participants in 2008. The average age of participants was 75.1 years (SD=8.2), with 1023 individuals (52.9%) being female. The average PDI of all samples was 14.2 at baseline, with disabled individuals showing a lower average PDI (13.8) compared to individuals without disability (14.4). Additionally, significant differences were observed between the disabled and non-disabled groups in most covariates, which validated the rationality of the sample features selected in this study.

**Table 1.** Descriptive statistics of participants in 2008.

| Variables | All samples (n=1933) | With disability (n=588) | Without disability (n=1345) | *P*-Value |
|---|---|---|---|---|
| PDI [Mean (SD)] | 14.2 (3.8) | 13.8 (3.9) | 14.4 (3.7) | .039* |
| Age [Mean (SD)] | 75.1 (8.2) | 80.4 (8.9) | 72.8 (6.6) | <.001* |
| Sex [N (%)] |  |  |  | <.001* |
| Male | 910 (47.0) | 184 (31.2) | 726 (53.9) |  |
| Female | 1023 (52.9) | 404 (68.7) | 619 (46.0) |  |
| Education [Mean (SD)] | 2.9 (3.7) | 1.8 (3.2) | 3.4 (3.8) | <.001* |
| Income [Mean (SD)] | 1.9 (2.3) | 1.9 (2.4) | 1.9 (2.3) | .564 |
| Marital Status [N (%)] |  |  |  | <.001* |
| Married and living together | 1121 (57.9) | 244 (41.4) | 877 (65.2) |  |
| Married and living alone | 61 (3.1) | 13 (2.2) | 48 (3.5) |  |
| Divorced | 6 (0.3) | 3 (0.5) | 3 (0.2) |  |
| Widowed | 727 (37.6) | 324 (55.1) | 403 (29.9) |  |
| Never married | 18 (0.9) | 4 (0.6) | 14 (1.0) |  |
| Self-reported Health Status [N (%)] |  |  |  | <.001* |
| Very good | 286 (14.7) | 61 (10.3) | 225 (16.7) |  |
| Good | 812 (42.0) | 209 (35.5) | 603 (44.8) |  |
| So so | 584 (30.2) | 183 (31.1) | 401 (29.8) |  |
| Bad | 237 (12.2) | 126 (21.4) | 111 (8.2) |  |
| Very bad | 14 (0.7) | 9 (1.5) | 5 (0.3) |  |
| Mental Health [Mean (SD)] | 19.2 (3.7) | 17.9 (3.7) | 19.8 (3.5) | <.001* |
| Social Participation [Mean (SD)] | 10.4 (4.7) | 8.1 (4.5) | 11.4 (4.4) | <.001* |
| Sleep Quality [N (%)] |  |  |  | .288 |
| Very good | 291 (15.0) | 60 (10.2) | 231 (17.1) |  |
| Good | 962 (49.7) | 272 (46.2) | 690 (51.3 ) |  |
| So so | 459 (23.7) | 167 (28.4) | 292 (21.7) |  |
| Bad | 201 (10.3) | 79 (13.4) | 122 (9.0) |  |
| Very bad | 20 (1.0) | 10 (1.7) | 10 (0.7) |  |
| SBP [Mean (SD)] | 135.5 (19.8) | 138.6 (20.4) | 134.2 (19.4) | .123 |
| DBP [Mean (SD)] | 79.2 (11.4) | 80.3 (12.3) | 78.7 (11.0) | .360 |
| Heart Rate [Mean (SD)] | 73.2 (8.6) | 73.7 (8.4) | 73.0 (8.7) | .229 |
| BMI [Mean (SD)] | 21.5 (3.7) | 21.0 (3.7) | 21.7 (3.7) | .158 |
| Calf Circumference [Mean (SD)] | 31.7 (6.4) | 30.7 (6.2) | 32.2 (6.4) | <.001* |
| Waist Circumference [Mean (SD)] | 83.4 (12.6) | 83.0 (13.1) | 83.5 (12.4) | .029* |
| Chronic Diseasesa Number<sup>a</sup> [Mean (SD)] | 0.8 (1.0) | 1.0 (1.0) | 0.7 (1.0) | .010* |

Note: N, the number of observations; SD, the standard deviation. For continuous variables, the Mann-Whitney U test was used to compare the disabled and non-disabled groups. For categorical variables, group differences were assessed using chi-square or Fisher's exact test.
<sup>a</sup>Chronic diseases include hypertension, diabetes, heart disease, stroke, asthma, tuberculosis, cancer, gastric diseases, arthritis, dementia, dyslipidemia, chronic nephritis.
\* Two-sided *P*-value < .05

### 3.2 Model training and learned dietary strategy patterns

This study developed the DRL model with two sub-models: the state model to simulate disability transitions and the policy model to determine effective PDI strategies. As shown in Supplementary Figure S1, the consistency loss of the state model monotonically decreased, indicating its excellent ability to learn individual state transition patterns. The joint loss of policy model fluctuated and gradually converged during training process, showing its active exploration of strategy spaces to avoid premature convergence to local optimum. Moreover, the cumulative reward displayed a monotonically increasing trend, indicating that the model stably converges to a higher reward range, thereby validating the improvement in strategy quality and the robustness of the training process.

Based on the baseline data in 2008, the model planned PDI strategies for the future time steps (2011, 2014, 2018). Figure 2 shows a heatmap of the differences between observed PDI and the adjusted PDI by the model, revealing the specific optimization pathways of the DRL-based system. The learned policy did not converge on a single universal dietary recommendation. Instead, for subgroups with different PDI, the model provided differentiated strategies that were adjusted over time. Overall, the recommended PDI values were concentrated in a relatively lower range (10-15) in 2011, whereas higher recommended PDI values became more common in later time points, reaching approximately 23-24 in 2014 and 23-28 in 2018. This pattern suggests that the DRL model learned time-varying and person-specific dietary adjustment paths rather than a fixed target PDI for all older adults.

**Figure 2.**
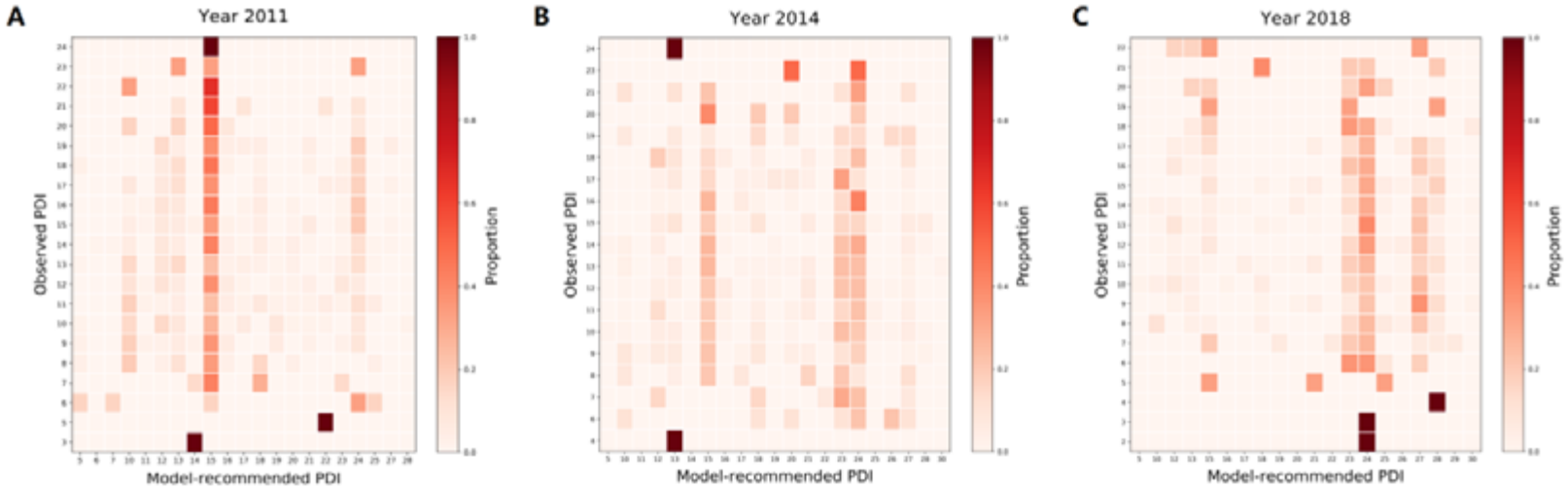
Observed and model-recommended PDI distributions across follow-up. Each colored cell indicates the proportion of participants assigned to a given model-recommended PDI level conditional on the observed PDI level, with darker shading indicating higher proportions. Cells without data are not shown.

### 3.3 Model evaluation in the held-out test set

Based on the PDI strategies recommended by the DRL model, we predicted the disability status of the test samples and compared them with observed disability levels. As shown in Supplementary Table S3, the observed disability levels of test samples exhibited a sharp upward trend, with the mean value increasing from 1.0 in 2008 to 3.7 in 2018. In contrast, the DRL model demonstrated strong performance on the test samples. As illustrated in Figure 3A, the predicted disability status of the test samples showed improvement over the same period, with a notable reduction in the proportion of high-disability subgroups and effective containment of disability progression in subgroups with low or moderate disability.

**Figure 3.**
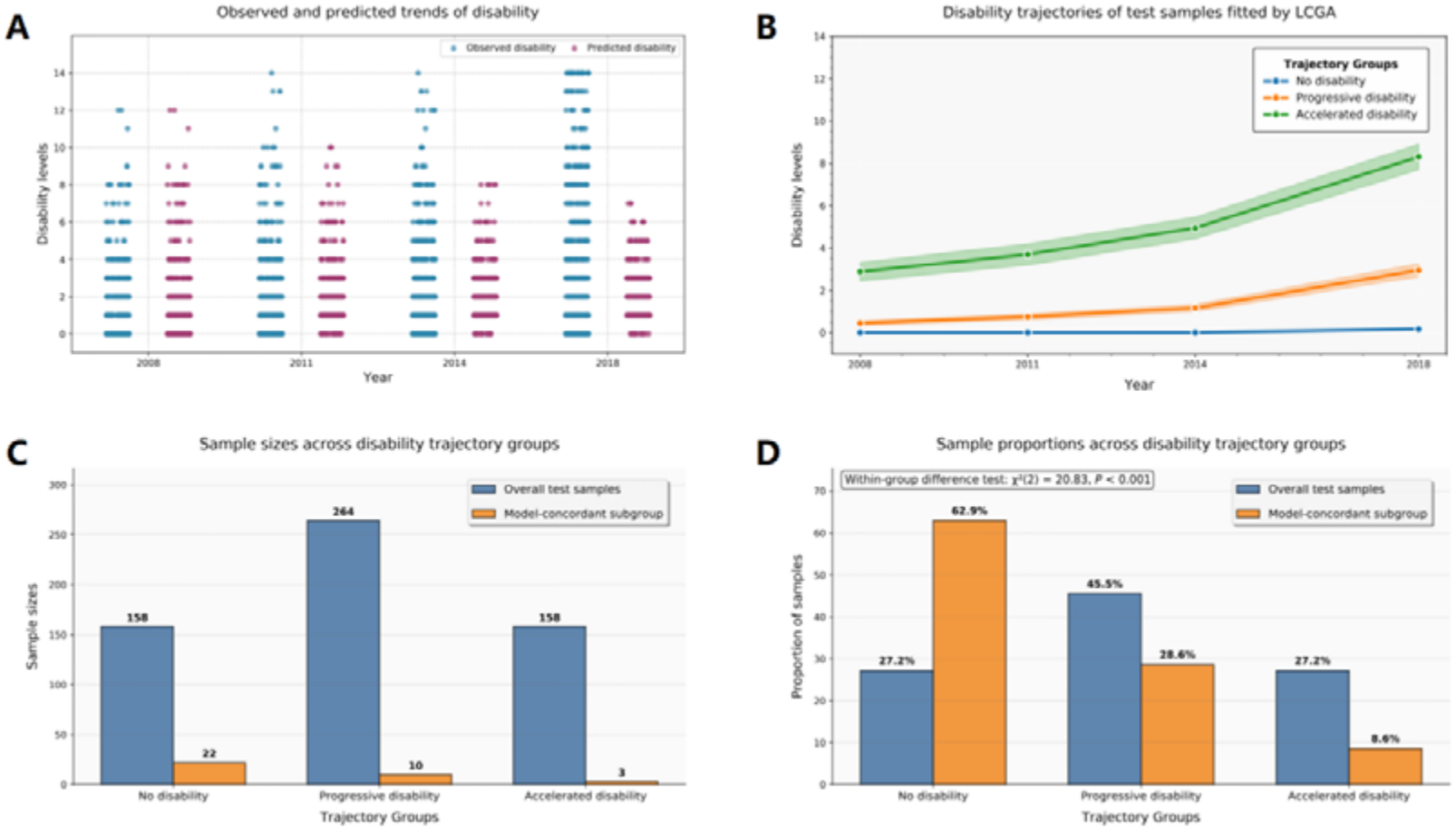
Performance evaluation of the DRL framework in the test set. (A) Observed disability trends and predicted trends with model-recommended PDI strategies in test samples. (B) Observed disability trajectories in the test set from 2008 to 2018. (C) Comparison of sample sizes across disability trajectory groups between the overall test sample and the model-concordant subgroup. (D) Comparison of sample proportions across disability trajectory groups between the overall test sample and the model-concordant subgroup.

To further examine whether the learned framework captured meaningful longitudinal structure, we fitted disability trajectories in the test samples using LCGA. Figure 3B displays the disability trajectories derived from the test samples, which were categorized into three types: No disability (n=158, 27.2%), Progressive disability (n=264, 45.5%) and Accelerated disability (n=158, 27.2%). We further selected individuals whose observed PDIs were consistent with adjusted PDIs by the DRL model, which were considered as the model-concordant subgroup of the data-driven model. Finally, we measured the disability trajectory distribution of the model-concordant subgroup and compared it with all test samples. The comparison results of the frequency and proportion of different trajectories are shown in Figure 3C and 3D. For the overall test samples, most individuals tended to exhibit the Progressive disability trajectory, while the Accelerated disability trajectory also accounted for a substantial proportion. In comparison, the model-concordant subgroup was more likely to maintain the trajectory of No disability (62.9%), with significantly lower proportions of Progressive disability trajectories and Accelerated disability trajectories (P<0.001). These results demonstrated that the DRL-based dietary decision framework was aligned with more favorable observed disability trajectories in longitudinal data.

### 3.4 Individualized multi-step forecasting

Utilizing the trained DRL model, we formulated multi-step PDI strategies and predicted disability levels of all individuals from 2018-2028. The distribution trends of PDI and disability for all samples are detailed in Supplementary Table S4 and S5 respectively. To more intuitively present the personalized interventions by the DRL model, we visualized the PDI adjustments from 2018 to 2021 for all samples through the sankey diagram. As shown in Figure 4A, even among participants with the same PDI in 2018, the model generated heterogeneous dietary recommendations, indicating that subsequent strategies were conditioned on broader individual state information rather than baseline diet alone. The supervised learning component in the model also constrained excessive divergence from observed dietary behavior, yielding smoother and more plausible transitions.

**Figure 4.**
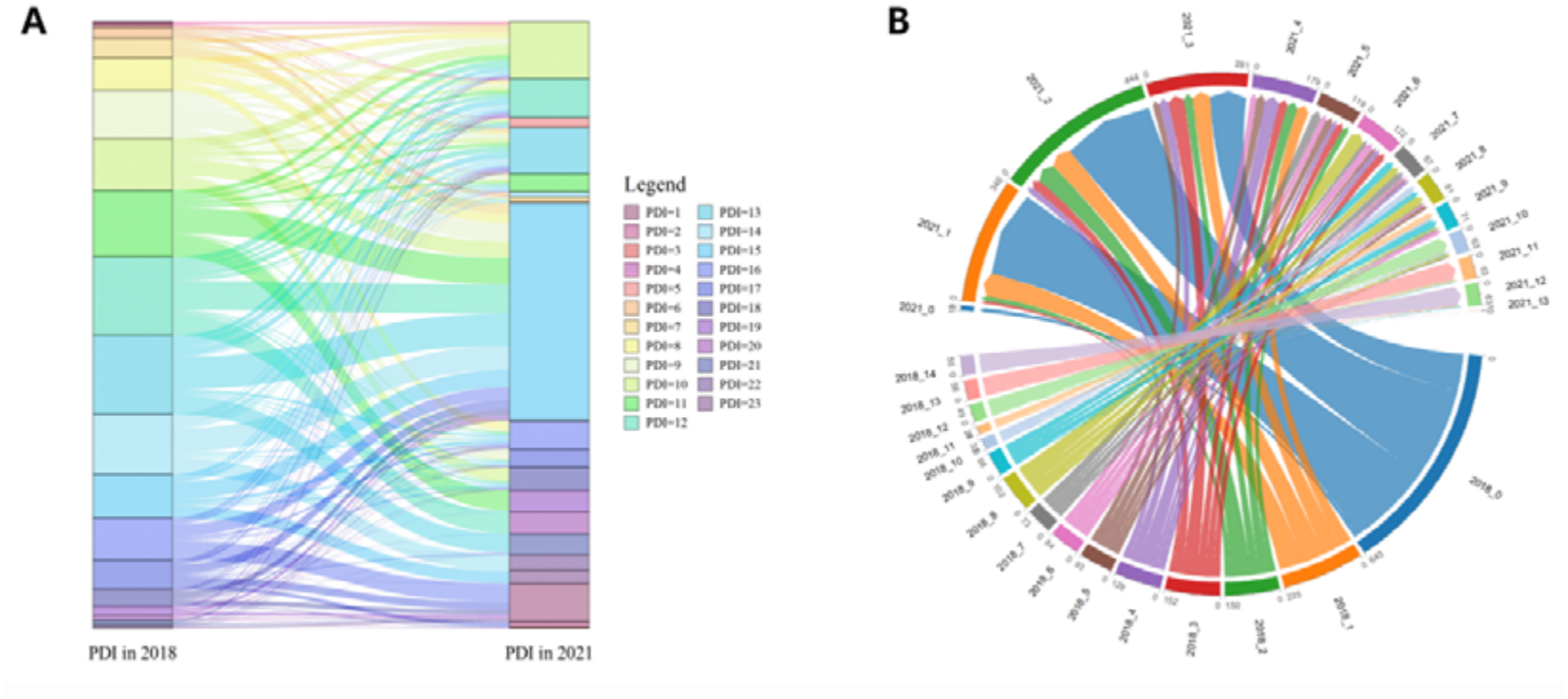
Individualized PDI strategies and predicted disability changes from 2018 to 2021. (A) Model-recommended PDI adjustment pathways from 2018 to 2021, with each node representing a distinct PDI level. Nodes without data are not shown. (B) Predicted transitions in disability status under model-recommended PDI strategies, with each node arc representing a disability level at a given time point (e.g., 2018_1 indicates disability level 1 in 2018). Node arcs without data are not shown.

Figure 4B shows the predicted changes in disability distribution under model-recommended PDI strategies between 2018 and 2021. For subgroups with low disability levels, the PDI interventions provided by the DRL model effectively prevented rapid deterioration of disability, maintaining individuals within low-disability states. For subgroups with high disability levels, the disability impairment of individuals would be alleviated when they adhere to the adjusted PDI strategies, even if they failed to return to the original state of low disability. These predicted patterns showed illustrative outputs of the learned decision framework, indicating individualized and habit-constrained dietary strategies and the corresponding future functional outcomes.

## 4. Discussion

In this longitudinal study of older adults, we developed a deep reinforcement learning framework to generate personalized plant-based dietary strategies for the reduction or delay of disability. Our central contribution is not simply the application of a new algorithm, but the reframing of dietary management for disability prevention as a sequential decision problem. Rather than asking whether a higher or lower plant-based diet score is associated with disability at the population level, our framework asks which dietary adjustment path may be more appropriate for a given individual as functional status, health conditions, and background characteristics evolve over time [3–6,8–10]. In this sense, the present study extends prior work on diet and disability by moving from static association toward dynamic, individualized decision support.

This shift is important in gerontology because disability is a cumulative and heterogeneous process. Older adults do not age along a single trajectory, and dietary recommendations that are beneficial on average may not be equally suitable across different functional states, comorbidity profiles, or habitual eating patterns [9–11,33,34]. From a clinical and public health perspective, the practical challenge is rarely to identify one universally optimal diet; rather, it is to identify feasible adjustments that may help preserve function while remaining compatible with a person’s routine and capacity. By incorporating supervised constraints on observed dietary behavior, our model was designed to generate recommendations that are not only reward-oriented but also behaviorally plausible. This feature makes the framework more relevant to real-world geriatric care than an unconstrained optimization strategy, particularly when long-term adherence and acceptability are central concerns [16,21,23,35–37].

Our findings support the promise of this framework. In the held-out test set, observed disability increased over time, whereas model-recommended strategies were associated with a lower predicted disability burden and a smaller proportion of severe disability states. In addition, participants whose observed PDI was concordant with model recommendations were more likely to belong to the no-disability trajectory than the overall test sample. Taken together, these results suggest that the model captured clinically meaningful patterns in longitudinal dietary and functional data. Therefore, it offered a proof-of-concept for how sequential decision-making algorithms can be applied to geriatric nutrition using in the real-world environment [20,24,31].

Another notable finding is that the model did not recommend a single uniform direction of dietary change across follow-up. Instead, recommended strategies varied according to baseline PDI and individual state profiles, with relatively lower PDI ranges appearing earlier in the modeled trajectory and higher PDI ranges becoming more common later. This pattern may reflect the fact that nutritional priorities can shift across stages of aging and disability progression. In earlier phases, preserving muscle mass and physical reserve may require attention to sufficient protein intake and broader nutritional adequacy, whereas in later phases, dietary patterns richer in plant-based components may be more relevant to inflammation, cardiometabolic regulation, and maintenance of functional independence [6,34,38–40]. Importantly, this interpretation should be regarded as hypothesis-generating rather than prescriptive. The model identifies potentially favorable adjustment paths from longitudinal data; it does not establish that the same dietary sequence should be uniformly recommended across all older adults.

The broader implication of this study is that AI may be most valuable in gerontology not when it replaces clinical judgment, but when it helps structure complex longitudinal decisions around functional outcomes. Most prior applications of machine learning in nutrition and aging have emphasized risk prediction or subgroup classification [12–16]. Our framework instead moves one step further by linking prediction with adaptive recommendation under explicit behavioral constraints. This positions AI as a supportive tool for precision nutrition in older adults, especially in contexts where repeated reassessment is needed and where the target is not short-term biomarker optimization, but the longer-term preservation of independence and functional capacity [11,21,34,35,41]. Thus, we envision that our framework could be deployed in real-time environments, such as inputting characteristics of older adults from various data streams into health monitoring platform equipped with DRL model to achieve dynamic prediction and intervention of individual disability.

Several limitations should be acknowledged. Firstly, the analysis was based on the CLHLS cohort, and the effectiveness of the findings to other populations, healthcare systems and dietary cultures remains uncertain. Secondly, although the individual state included multidimensional variables, there might be other confounding factors; however, they were unlikely to affect the effectiveness of PDI strategies, since PDI adjustments were primarily based on reward mechanisms related to disability levels.

## 5. Conclusion

In conclusion, this study suggests that dietary management for disability prevention in older adults may be more usefully conceptualized as a longitudinal, individualized and habit-constrained decision problem rather than a static dietary association. Using repeated measures from a large aging cohort, we developed a deep reinforcement learning framework that learned personalized plant-based dietary adjustment strategies associated with more favorable disability trajectories in the longitudinal data. These findings provide proof-of-concept evidence that the DRL framework can be used to support adaptive nutritional decision-making around functional outcomes in later life, which offer a foundation for decision-support tools that integrate precision eating with the goals of healthy aging, functional preservation and maintenance of independence.

## List of abbreviations

DRL: Deep Reinforcement Learning
CLHLS: Chinese Longitudinal Healthy Longevity Survey
PDI: Plant-Based Diet Index
AI: Atificial Intelligence
ADL: Activities of Daily Living
IADL: Instrumental Activities of Daily Living
MDP: Markov Decision Process
LCGA: Latent Class Growth Analysis

## Declarations

### Ethics approval and consent to participate

This study was based on publicly available data of CLHLS, which has received approval from the Research Ethics Committee of Peking University (Reference: IRB00001052-13074). All participants have provided written informed consent.

### Consent for publication

Not applicable

### Availability of data and materials

The data used in this study were sourced from the CLHLS, which are publicly available on the CLHLS website: https://opendata.pku.edu.cn/dataverse/CHADS

### Authors’ contributions

ZH and MX designed this study. ZH performed the statistical analysis and drafted the manuscript. MX revised the manuscript and was responsible for the submission. All authors read and approved the final manuscript.

## Acknowledgments

The authors thank the participants and staff of the Chinese Longitudinal Healthy Longevity Survey (2008-2018) for their valuable contributions.

