## Supplementary Material for "Habit-Constrained Dynamic Optimization of Plant-Based Dietary Strategies for Disability Prevention in Older Adults: A Deep Reinforcement Learning Study"

**Supplementary Materials**

**1. Supplemental figures**

Figure S1. Detailed training process of the DRL model

**2. Supplemental tables**

Table S1. Criteria for mental health evaluation in the CLHLS

Table S2. Criteria for social participation evaluation in the CLHLS

Table S3. Distribution of observed disability levels in test samples across different waves from 2008 to 2018

Table S4. Distribution of PDI strategies generated by the DRL model across different waves from 2018 to 2028

Table S5. Distribution of predicted disability under model-recommended PDI strategies across different waves from 2018 to 2028

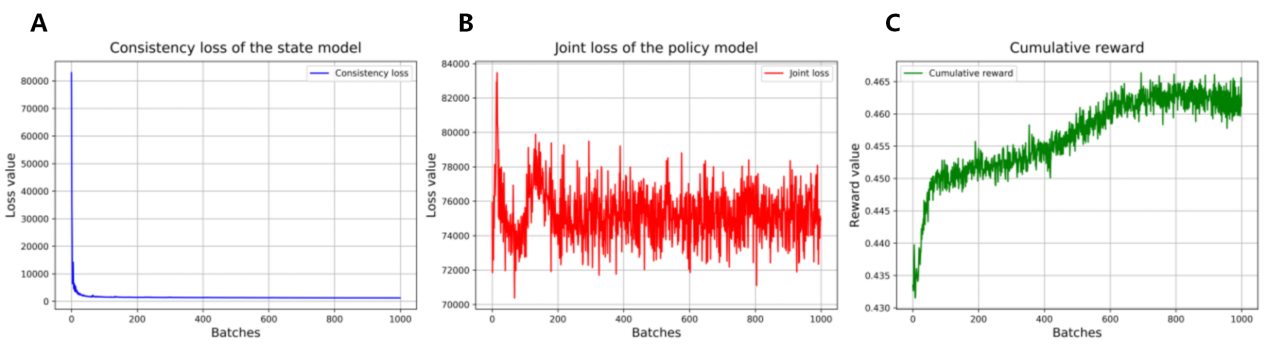

**Figure S1.** Detailed training process of the DRL model. (A) Consistency loss of the state model across different training batches; (B) Joint loss of the policy model across different training batches; (C) Cumulative reward values across different training batches.

**Table S1.** Criteria for mental health evaluation in the CLHLS

| **Questions** | **Answers** | **Score** |
| --- | --- | --- |
| No matter what happens, can you  take it easy? | Very much so | 4 |
|  | Somewhat | 3 |
|  | Average | 2 |
|  | Not really | 1 |
|  | Not at all | 0 |
| Do you like to keep things clean  and tidy? | Like it very much | 4 |
|  | Like it | 3 |
|  | Average | 2 |
|  | Dislike it | 1 |
|  | Dislike it very much | 0 |
| Do you often feel nervous or  afraid? | Always | 0 |
|  | Often | 1 |
|  | Sometimes | 2 |
|  | Seldom | 3 |
|  | Never | 4 |
| Do you often feel lonely? | Always | 0 |
|  | Often | 1 |
|  | Sometimes | 2 |
|  | Seldom | 3 |
|  | Never | 4 |

**Continued (Table S1)**

| **Questions** | **Answers** | **Score** |
| --- | --- | --- |
| Can you make your own decisions  about your own affairs? | Always | 4 |
|  | Often | 3 |
|  | Sometimes | 2 |
|  | Seldom | 1 |
|  | Never | 0 |
| Do you feel that you become  more useless as you get older? | Always | 0 |
|  | Often | 1 |
|  | Sometimes | 2 |
|  | Seldom | 3 |
|  | Never | 4 |
| Do you feel as happy as when  you were young? | Much happier | 4 |
|  | Somewhat happier | 3 |
|  | Same | 2 |
|  | Somewhat less happy | 1 |
|  | Much less happy | 0 |

Note: CLHLS, the Chinese Longitudinal Healthy Longevity Survey.

**Table S2.** Criteria for social participation evaluation in the CLHLS

| **Items** | **Frequency** | **Score** |
| --- | --- | --- |
| Household chores (cooking, taking  care of children, etc.) | Almost every day | 4 |
|  | Not every day, but at least once a week | 3 |
|  | Not every week, but at least once a month | 2 |
|  | Not every month, but sometimes | 1 |
|  | Do not participate | 0 |
| Personal outdoor activities (Visiting neighbors and socializing with  friends, etc.) | Almost every day | 4 |
|  | Not every day, but at least once a week | 3 |
|  | Not every week, but at least once a month | 2 |
|  | Not every month, but sometimes | 1 |
|  | Do not participate | 0 |
| Gardening and keeping pets | Almost every day | 4 |
|  | Not every day, but at least once a week | 3 |
|  | Not every week, but at least once a month | 2 |
|  | Not every month, but sometimes | 1 |
|  | Do not participate | 0 |

**Continued (Table S2)**

| **Items** | **Frequency** | **Score** |
| --- | --- | --- |
| Reading books and newspapers,  using the internet | Almost every day | 4 |
|  | Not every day, but at least once a week | 3 |
|  | Not every week, but at least once a month | 2 |
|  | Not every month, but sometimes | 1 |
|  | Do not participate | 0 |
| Raising poultry or livestock | Almost every day | 4 |
|  | Not every day, but at least once a week | 3 |
|  | Not every week, but at least once a month | 2 |
|  | Not every month, but sometimes | 1 |
|  | Do not participate | 0 |
| Playing cards or mahjong | Almost every day | 4 |
|  | Not every day, but at least once a week | 3 |
|  | Not every week, but at least once a month | 2 |
|  | Not every month, but sometimes | 1 |
|  | Do not participate | 0 |

**Continued (Table S2)**

| **Items** | **Frequency** | **Score** |
| --- | --- | --- |
| Watching TV or listening to  the radio | Almost every day | 4 |
|  | Not every day, but at least once a week | 3 |
|  | Not every week, but at least once a month | 2 |
|  | Not every month, but sometimes | 1 |
|  | Do not participate | 0 |

Note: CLHLS, the Chinese Longitudinal Healthy Longevity Survey.

**Table S3.** Distribution of observed disability levels in test samples across different waves from 2008 to 2018

| **Disability levels** | **Wave 2008** | **Wave 2011** | **Wave 2014** | **Wave 2018** |
| --- | --- | --- | --- | --- |
| No disability [N (%)] | 392 (67.6) | 341 (58.8) | 288 (49.7) | 194 (33.4) |
| Level 1 [N (%)] | 59 (10.2) | 71 (12.2) | 76 (13.1) | 64 (11.0) |
| Level 2 [N (%)] | 43 (7.4) | 56 (9.7) | 55 (9.5) | 42 (7.2) |
| Level 3 [N (%)] | 25 (4.3) | 36 (6.2) | 42 (7.2) | 50 (8.6) |
| Level 4 [N (%)] | 25 (4.3) | 22 (3.8) | 27 (4.7) | 37 (6.4) |
| Level 5 [N (%)] | 7 (1.2) | 13 (2.2) | 23 (4.0) | 25 (4.3) |
| Level 6 [N (%)] | 9 (1.6) | 11 (1.9) | 18 (3.1) | 25 (4.3) |
| Level 7 [N (%)] | 6 (1.0) | 8 (1.4) | 17 (2.9) | 30 (5.2) |
| Level 8 [N (%)] | 9 (1.6) | 6 (1.0) | 16 (2.8) | 31 (5.3) |
| Level 9 [N (%)] | 2 (0.3) | 7 (1.2) | 5 (0.9) | 22 (3.8) |
| Level 10 [N (%)] | 0 (0) | 4 (0.7) | 3 (0.5) | 13 (2.2) |
| Level 11 [N (%)] | 1 (0.2) | 1 (0.2) | 1 (0.2) | 6 (1.0) |
| Level 12 [N (%)] | 2 (0.3) | 0 (0) | 5 (0.9) | 9 (1.6) |
| Level 13 [N (%)] | 0 (0) | 3 (0.5) | 3 (0.5) | 12 (2.1) |
| Level 14 [N (%)] | 0 (0) | 1 (0.2) | 1 (0.2) | 20 (3.4) |
| Average levels  [Mean (SD)] | 1.0 (2.0) | 1.3 (2.4) | 1.9 (2.8) | 3.7 (4.1) |

Note: N denotes the number of observations. SD denotes the standard deviation. No disability indicates the disability level of zero. Average levels represent the mean disability levels of samples during different waves.

**Table S4.** Distribution of PDI strategies generated by the DRL model across different waves from 2018 to 2028

| **PDI strategies** | **Wave 2018**  **[N (%)]** | **Wave 2021**  **[N (%)]** | **Wave 2024**  **[N (%)]** | **Wave 2028**  **[N (%)]** |
| --- | --- | --- | --- | --- |
| PDI=0 | 0 (0) | 0 (0) | 0 (0) | 0 (0) |
| PDI=1 | 1 (<0.1) | 0 (0) | 0 (0) | 0 (0) |
| PDI=2 | 1 (<0.1) | 0 (0) | 0 (0) | 0 (0) |
| PDI=3 | 1 (<0.1) | 3 (0.1) | 1 (<0.1) | 1 (<0.1) |
| PDI=4 | 7 (0.4) | 0 (0) | 1 (<0.1) | 0 (0) |
| PDI=5 | 9 (0.5) | 32 (1.7) | 7 (0.4) | 5 (0.3) |
| PDI=6 | 35 (1.8) | 6 (0.3) | 0 (0) | 0 (0) |
| PDI=7 | 61 (3.2) | 14 (0.7) | 2 (0.1) | 1 (<0.1) |
| PDI=8 | 104 (5.4) | 1 (<0.1) | 0 (0) | 0 (0) |
| PDI=9 | 153 (7.9) | 1 (<0.1) | 0 (0) | 0 (0) |
| PDI=10 | 165 (8.5) | 180 (9.3) | 17 (0.9) | 2 (0.1) |
| PDI=11 | 212 (11.0) | 58 (3.0) | 3 (0.2) | 2 (0.1) |
| PDI=12 | 251 (13.0) | 124 (6.4) | 17 (0.9) | 4 (0.2) |
| PDI=13 | 250 (12.9) | 147 (7.6) | 43 (2.2) | 6 (0.3) |
| PDI=14 | 191 (9.9) | 16 (0.8) | 8 (0.4) | 0 (0) |
| PDI=15 | 140 (7.2) | 693 (35.9) | 216 (11.2) | 24 (1.2) |
| PDI=16 | 133 (6.9) | 88 (4.6) | 28 (1.4) | 5 (0.3) |
| PDI=17 | 92 (4.8) | 58 (3.0) | 37 (1.9) | 5 (0.3) |
| PDI=18 | 55 (2.8) | 72 (3.7) | 142 (7.3) | 13 (0.7) |
| PDI=19 | 30 (1.6) | 70 (3.6) | 47 (2.4) | 5 (0.3) |
| PDI=20 | 14 (0.7) | 70 (3.6) | 81 (4.2) | 12 (0.6) |
| PDI=21 | 16 (0.8) | 66 (3.4) | 121 (6.3) | 40 (2.1) |
| PDI=22 | 11 (0.6) | 51 (2.6) | 12 (0.6) | 6 (0.3) |
| PDI=23 | 1 (<0.1) | 41 (2.1) | 541 (28.0) | 205 (10.6) |
| PDI=24 | 0 (0) | 121 (6.3) | 429 (22.2) | 679 (35.1) |
| PDI=25 | 0 (0) | 14 (0.7) | 26 (1.3) | 29 (1.5) |
| PDI=26 | 0 (0) | 4 (0.2) | 29 (1.5) | 93 (4.8) |
| PDI=27 | 0 (0) | 0 (0) | 83 (4.3) | 469 (24.3) |
| PDI=28 | 0 (0) | 3 (0.2) | 40 (2.1) | 309 (16.0) |
| PDI=29 | 0 (0) | 0 (0) | 1 (<0.1) | 5 (0.3) |
| PDI=30 | 0 (0) | 0 (0) | 1 (<0.1) | 13 (0.7) |

Note: N denotes the number of observations.

**Table S5.** Distribution of predicted disability under model-recommended PDI strategies across different waves from 2018 to 2028

| **Disability levels** | **Wave 2018**  **[N (%)]** | **Wave 2021**  **[N (%)]** | **Wave 2024**  **[N (%)]** | **Wave 2028**  **[N (%)]** |
| --- | --- | --- | --- | --- |
| No disability | 643 (33.2) | 13 (0.7) | 10 (0.5) | 3 (0.2) |
| Level 1 | 225 (11.6) | 346 (17.9) | 198 (10.2) | 88 (4.6) |
| Level 2 | 150 (7.7) | 431 (22.3) | 265 (13.7) | 130 (6.7) |
| Level 3 | 152 (7.8) | 281 (14.5) | 364 (18.8) | 176 (9.1) |
| Level 4 | 129 (6.6) | 179 (9.3) | 312 (16.1) | 273 (14.1) |
| Level 5 | 93 (4.8) | 119 (6.2) | 171 (8.8) | 208 (10.8) |
| Level 6 | 84 (4.3) | 122 (6.3) | 133 (6.9) | 351 (18.2) |
| Level 7 | 73 (3.7) | 87 (4.5) | 89 (4.6) | 198 (10.2) |
| Level 8 | 102 (5.2) | 81 (4.2) | 92 (4.8) | 98 (5.1) |
| Level 9 | 66 (3.4) | 71 (3.7) | 76 (3.9) | 116 (6.0) |
| Level 10 | 32 (1.6) | 63 (3.3) | 68 (3.5) | 83 (4.3) |
| Level 11 | 24 (1.2) | 63 (3.3) | 54 (2.8) | 62 (3.2) |
| Level 12 | 49 (2.5) | 63 (3.3) | 57 (2.9) | 71 (3.7) |
| Level 13 | 56 (2.8) | 13 (0.7) | 38 (2.0) | 49 (2.5) |
| Level 14 | 55 (2.8) | 1 (<0.1) | 6 (0.3) | 27 (1.4) |

Note: N denotes the number of observations. No disability indicates the disability level of zero.
